# Patients’ perspectives on using the Bedside Exercises for hospital FITness (BE-FIT) – Hospital Recovery App to support surgical recovery: A qualitative descriptive study

**DOI:** 10.64898/2026.12.21.26371094

**Authors:** Shanzay Mehrani, Amy Wenzel, Zahra Kanji, Syed Hasan, Tracey O. Ang, Rachelle Davies, Rachel G. Khadaroo, Jude Spiers

**Author notes:** Corresponding author: Rachel G. Khadaroo, MD, PhD, Department of Surgery, Walter C. Mackenzie Health Sciences Centre, University of Alberta, 8440 112 St NW, Edmonton, AB, Canada T6G 2B7.

## Abstract

**Background:** Early postoperative mobilization is critical to reducing in-hospital complications and maintaining function, but limited staff and resources make consistent implementation challenging. Bedside Exercises for hospital FITness (BE-FIT) is a program that encourages patients to complete simple mobility exercises independently while in hospital. It has been developed into a mobile application. BE-FIT is designed to be used alongside standard care and rehabilitation services during hospitalization.

**Methods:** This qualitative descriptive study explored postoperative patients’ experiences with the digital BE-FIT program at a tertiary-care hospital. We conducted semi-structured interviews with 29 participants (mean age 59.5 years; 55% male) to explore engagement, barriers, facilitators, and recommendations on the BE-FIT mobile application.

**Results:** Participants reported high satisfaction with the BE-FIT app because it positively affected exercise motivation and early post-surgery recovery. Motivation, shaped by participants’ recovery goals and perceived program benefits, most strongly influenced engagement with BE-FIT. Participants perceived the exercises as appropriate for their early recovery stage, and they valued the inclusion of multiple instructional formats. External factors influencing motivation included provider and family encouragement, when the application was introduced, and postoperative side effects such as pain, fatigue, and medication effects. Recommendations to improve the app included more individualized exercises and an easier onboarding process.

**Conclusion:** Patient experiences indicate BE-FIT is a valuable tool for supporting postoperative mobilization and functional recovery. Patient motivation and encouragement from providers and family members positively influence engagement with the program. Introducing BE-FIT preoperatively may further empower patients through early education and preparation, supporting their motivation and participation in postoperative mobilization. Ultimately, BE-FIT provided patients with a novel tool to enhance their postoperative recovery, build knowledge and confidence, and encourage participation in early mobilization after surgery.

## Introduction

Early postoperative mobilization consists of simple functional activities initiated early in the postoperative recovery period [1] and it is recognized as a crucial component of Enhanced Recovery After Surgery (ERAS) to support the return to normal movement following surgery [2]. Postoperative exercise interventions are also a promising supplement beyond usual care and have been shown to improve functional ability [3], reduce the length of hospital stays [4], decrease the risk of postoperative complications [4, 5], reduce pain [4] and improve health-related quality of life [3]. As such, early mobilization is strongly recommended after various surgical procedures, including total hip and knee replacements [6], major head and neck surgeries [5, 7], and colorectal surgery [8]. For older adults, early mobilization is particularly important due to their increased risk of complications [9,10], functional decline [11], and frailty [12]. For many older adults, maintaining the ability to age in the community is a priority, making functional ability essential for independence in activities of daily living [13]. As life expectancy increases, early postoperative mobilization may play an increasingly important role in supporting functional recovery among older adults.

The World Health Organization predicts that one-sixth of the global population will be older than 60 years by 2030 [14]. Older adults, particularly those who are frail, are more likely than other age groups to undergo major surgery [15, 16]. As the proportion of older adults in the population grows, the demand for surgical procedures among this population is also expected to grow [15, 16]. This has important implications for the healthcare system as a whole. First, supporting outcomes that older adults value and that contribute to quality of life, such as maintaining functional independence [13, 17], will be increasingly important to delivering patient-centered care. Second, the overall cost of publicly funded healthcare is rising faster than inflation, in part because of an aging population [18,19]. As such, interventions that can reduce the cost per surgical patient are of particular interest. Growing evidence for early mobilization indicates it is becoming a more important component of perioperative care [1–9]. However, several practical barriers to early mobilization remain, including limited resources, such as inadequate staffing and high provider workloads, as well as physical environmental constraints unsuitable for mobilization [20].

Digital health strategies may complement healthcare provider support by helping patients initiate basic mobility activities during the early stages of postoperative recovery, particularly when healthcare resources may be limited. The Bedside Exercises for hospital FITness (BE-FIT) program was first developed in 2014 as one component of an Elder-friendly Approaches to the Surgical Environment (EASE) [21]. BE-FIT is an evidence-based functional exercise program that promotes patient-led mobilization tailored to their functional ability [16]. It is not intended to replace rehabilitation services, but rather serves as an addition, supporting more patients in accessing basic early mobilization activities that can feasibly be seen by a physical or occupational therapist. The bed-, chair-, and standing-based exercises part of the BE-FIT program were designed by a multidisciplinary team, including rehabilitation specialists (physiotherapists, occupational therapists, kinesiologists), surgeons, and nurses. BE-FIT was initially introduced to patients through paper-based handouts and has recently developed into a mobile application that allows patients to view video demonstrations and complete exercises independently. The BE-FIT Hospital Recovery App, alongside its paper counterpart (S1 File), has been implemented on four surgical wards at a large, urban, tertiary-care hospital. This study aimed to explore patients’ experiences with the BE-FIT app and their perceptions of how the program contributed to their postoperative recovery.

## Methods

### Study Design

This qualitative descriptive study explored patients’ experiences with the BE-FIT mobile application (available at https://www.befit4u.com/), which is designed to facilitate early postoperative mobilization during hospitalization. A qualitative descriptive design acknowledges the subjective nature of the phenomenon and the diversity of participants’ experiences [22, 23]. It also supports presenting results that reflect the language and intent of the original research question [23]. This design allowed us to explore patients’ experiences with the BE-FIT app, including their engagement, perceived barriers and facilitators, and recommendations for enhancing technology-supported postoperative care. It also offered insight into how BE-FIT supported participation in rehabilitation activities and whether participants perceived it as a bridge to additional exercise and recovery strategies.

We drew on the Capability, Opportunity, and Motivation-Behaviour (COM-B) model [24] to contextualize the study and inform the interview guide (S2 File), providing a framework for exploring patients’ experiences with BE-FIT.

### Study Setting & Participants

The study was conducted at a large tertiary-care hospital in Western Canada that provides postoperative care across 14 clinical divisions reflecting a wide variety of surgical specialties.

The BE-FIT mobile application was implemented on four surgical units where early mobilization is essential to postoperative recovery. The units included general surgery, otolaryngology, hepatobiliary surgery, and urology. We included participants aged 18 years or older who had undergone a postoperative recovery period on a participating surgical unit, engaged with the BE-FIT program as part of their care through the app or paper-based handouts (S1 File), and provided informed consent to participate in the study. Participants who were medically unstable, unable to communicate in English, or cognitively unable to participate in an interview were excluded.

Ethical approval for this study was granted by the University of Alberta Health Research Ethics Board – Health Panel, ID: Pro00093032. All participants provided informed consent prior to data collection. Informed consent was obtained verbally when participants completed interviews by telephone or when written consent could not be obtained before discharge.

Research team members (SM, AW, SH, RD, RK) followed the COLLECT Interview Consent and Guide (S2 File) to obtain consent and document appropriately in REDCap before beginning each interview. Interview responses were not routinely returned to participants for review; however, they could request a copy of their interview notes as outlined in the consent materials (S2 File).

### Recruitment

We used consecutive sampling to recruit eligible postoperative patients from October 2025 to May 2026. Clinical care staff identified potentially eligible patients, who were then approached in-person by the research team to introduce BE-FIT and explain the study’s purpose and procedures, in accordance with ethics-approved procedures. Patients who indicated interest were invited to participate in a follow-up interview, scheduled either near discharge or after their hospital stay, depending on their preference. We made up to three follow-up calls to participants who did not respond to the initial contact. No repeat interviews were conducted. Recruitment continued until data saturation was achieved which was indicated by the absence of new emerging concepts as subsequent participants were interviewed.

### Data Collection

We conducted semi-structured interviews lasting 15-30 minutes, either in person during the hospital stay or by telephone after discharge, depending on participant preference. Interviews were conducted individually between the research team member (SM, AW, SH, RD, RK) and the participant, with no other individuals present. No prior relationship was established between the researchers conducting the interviews and the participants. Participants were informed of the study’s purpose and the researcher’s role and involvement prior to the start of the interview.

A structured interview guide explored participants’ experiences using COM-B [24] with predetermined open-ended questions (S2 File). This supported consistency across interviews while allowing flexibility to explore participant-driven topics [25]. We piloted the interview guide with the first eight participants and subsequently reviewed their interview notes as a research team to identify areas for refinement and modify interview questions accordingly. As part of this process, we added additional demographic questions. Concurrent data collection and analysis allowed us to add questions that explored factors contributing to changes in motivation and engagement over time, including technological capability.

During telephone interviews, research team members (SM, AW, SH, RD, RK) independently documented participant responses in real time by typing detailed interview notes to capture key statements. All data and responses were securely stored in REDCap in accordance with institutional data management procedures. Each participant was assigned a unique identification (ID) number to maintain confidentiality. Interviews were not audio- or video-recorded.

### Analysis

We employed inductive manifest content analysis to analyze the data [26, 27]. First, we reviewed participants’ interview notes for accuracy and de-identified the data. We began our analysis with the first eight pilot interviews and included them in the final dataset. During the pilot study, each coder (SM, AW, ZK, TA) coded interview notes independently. We then met as a team to discuss and review coding until we achieved consistency in interpreting and coding the data. We developed a preliminary coding structure from the pilot interview and adapted it as we analyzed each interview. For the remaining 21 participants, two coders (SM, ZK; AW, TA) were assigned to each participant ID, and met to discuss and resolve coding discrepancies. Any discrepancies that could not be resolved within the coding pairs were brought to the coding team (SM, AW, ZK, TA, JS) for discussion.

Coding techniques included open coding and *in vivo* coding, where initial codes were derived from participants’ statements. With guidance from JS, an experienced qualitative researcher, we developed categories based on these initial codes and grouped related participant statements within each category. Related categories were combined to develop broader themes and subthemes, forming a coding tree. Coding was cyclical, with the coding tree continually reviewed and restructured as additional interviews were analyzed. Regular discussion with JS informed the refinement of codes, themes, and subthemes throughout the analysis. Throughout this process, participants were not asked to review or provide feedback on the data analysis or study findings.

We maintained rigour [28] by ensuring an adequate sample, as indicated by a wide variation in responses and the absence of new conceptual categories as additional participants were interviewed. The research team included medical, nursing and kinesiology students and staff, allowing multiple perspectives on data interpretation and analysis. Because qualitative interpretation is subjective, regular team meetings allowed the team to critically examine different interpretations and resolve coding discrepancies through discussion. This collaborative process helped reduce individual biases and support the credibility of the findings.

The COnsolidated criteria for REporting Qualitative research (COREQ) [29] (S3 File) was used to guide manuscript preparation and ensure comprehensive reporting of the study.

## Results

### Participant Characteristics

A total of 29 participants consented to participate. The average age was 59.5 years; 55% of participants were men. Following the eight pilot interviews, we expanded demographic questions, and additional demographic information was collected from 21 participants (n=21). Of these, 14 reported completing at least some post-secondary education. Most (n=13) participants had not been admitted to hospital at any other time that year, and the median length of stay before BE-FIT introduction was 7 days (x̃ of 7; range: 1 to 49 days) (Table 1).

**Table 1.**
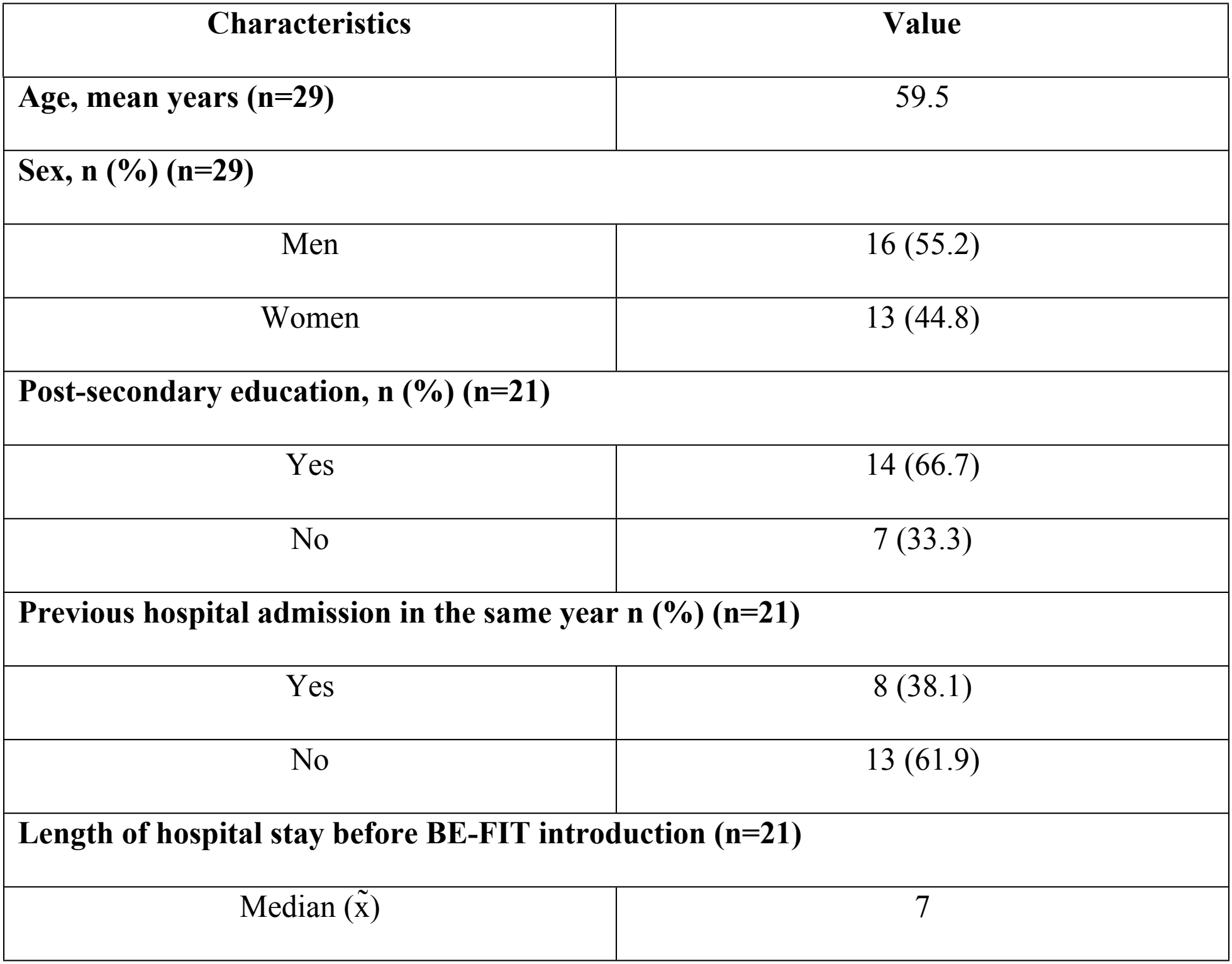
Participant characteristics.

| **Characteristics** | **Value** |
|---|---|
| **Age, mean years (n=29)** | 59.5 |
| **Sex, n (%) (n=29)** |  |
| Men | 16 (55.2) |
| Women | 13 (44.8) |
| **Post-secondary education, n (%) (n=21)** |  |
| Yes | 14 (66.7) |
| No | 7 (33.3) |
| **Previous hospital admission in the same year n (%) (n=21)** |  |
| Yes | 8 (38.1) |
| No | 13 (61.9) |
| **Length of hospital stay before BE-FIT introduction (n=21)** |  |
| Median (x̃) | 7 |

### BE-FIT Format Usage

Of the 29 participants, 26 reported using at least one BE-FIT resource. Among these participants, 16 used only the mobile application, 6 used only the paper handouts, and 4 used both resources. The remaining 3 participants did not use either despite being introduced to both.

### Positive experiences with the BE-FIT app

Most participants used the BE-FIT app exclusively during their post-operative hospital stay, and some continued using it throughout their transition home. Overall, the experiences were largely positive. Participants reported that the app supported physical recovery by reducing stiffness, engaging sore muscles and encouraging movement following prolonged bed rest or limited mobility. Many found it particularly helpful in the early stages of recovery. One participant stated, “*I had trouble walking after lying down for a week. Once … I got the BE-FIT app that shaky, wobbly feeling went away*” (ID 113).

Participants recognized that recovery required patience and consistent effort, noting that “*recovery is a gradual process and not something that happens overnight and [is] not a miracle*” (ID 25). Beyond physical recovery, participants found that the BE-FIT app supported their mental health by providing a routine, as “*there [was] nothing to do so it gave [me] a routine to use*” (ID 119). Others appreciated the educational content embedded within the app, including breathing and muscle exercises, as well as general health information.

Many participants expressed positive attitudes toward integrating technology into healthcare. Participants discussed innovations such as robot-assisted surgeries, artificial intelligence screening models, and wound vacuum systems, and viewed BE-FIT as another example of technological innovation to support postoperative patient rehabilitation. They described being familiar with technology to support their recovery, stating that they had “*already been using technology for recovery*” (ID 82), and others also appreciated the convenience of accessing rehabilitation exercises directly through their personal smartphones.

Overall, the app was considered “*well designed*” (ID 26) and “*very easy to navigate*” (ID 52). The clear layout, instructional videos, and visual demonstrations made the exercises easy to understand and follow, while specific features like photo journaling and the pain scale were also viewed positively. However, several participants found the survey pop-up notifications repetitive and unnecessary, indicating a need to refine this feature to improve user experience.

### Negative experiences with the BE-FIT app

Despite positive experiences, participants identified two primary barriers to engaging with the BE-FIT app: pain and limited technological capability. In the initial recovery phase, pain made it difficult to complete the exercises and reduced motivation to be active as one participant stated, “*[it’s] easy to just lay still when in pain*” (ID 33). Technological capability also strongly influenced patients’ experience with the app. Participants who were familiar with technology, including those who regularly used it at work, generally found the BE-FIT app straightforward to navigate.

In contrast, participants with lower technological confidence found the app challenging, frustrating, and mentally demanding, particularly while recovering from anesthesia. Several participants required additional support from a family member or a research assistant to complete the initial sign-up process and create a personal profile on the app. One participant reported that the “*initial login and feeling out the app was a little complicated, [and] I had to do it twice before it successfully logged in*” (ID 113). However, they later found the app relatively easy to use. While most participants became comfortable using the app after initial onboarding, a small number continued to experience navigation difficulties or chose not to explore the app further because they lacked motivation or did not perceive it as relevant. Instead, some participants preferred the paper-based BE-FIT handout, describing it as a simpler alternative to the app, either for the duration of their stay or while medications made their “*head not clear*” (ID 33).

Beyond these general positive and negative experiences, the qualitative data analysis generated three overarching themes describing participants’ experiences with the BE-FIT program (Fig 1).

**Fig 1.**
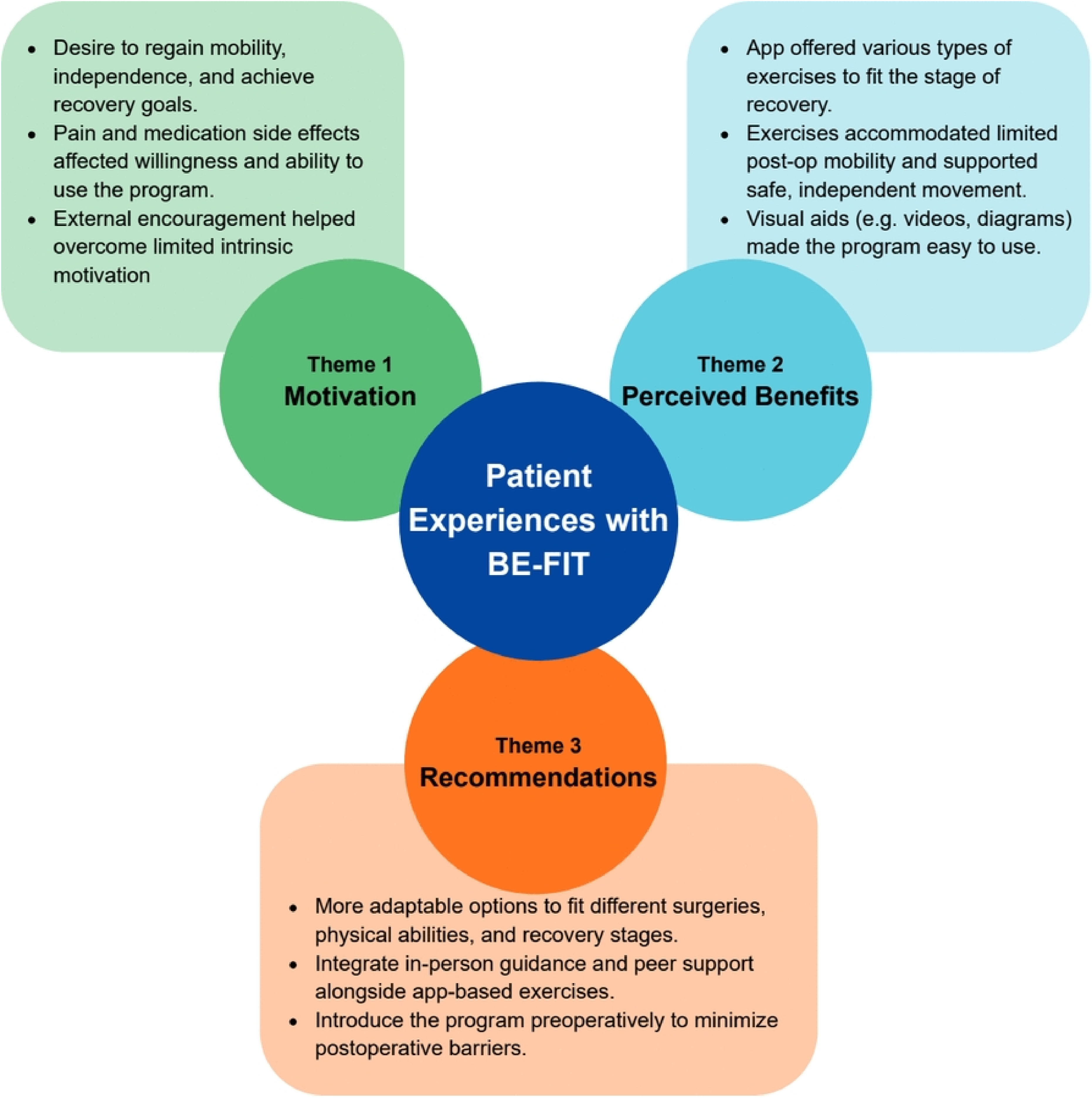
Overview of themes and key findings describing postoperative patients’ experiences with the BE-FIT program.

### Theme 1. Motivation

Motivation reflected participants’ fluctuating internal drive and external influences that affected their willingness to initiate, continue, or discontinue engagement with the BE-FIT program during recovery. We found that motivation was not static but shaped by the perceived need for recovery, physical condition, when the app was introduced, emotional readiness, and the presence (or absence) of external encouragement from others. Participants’ motivation was the strongest influence on their engagement with the program.

#### Subtheme 1.1. Motivation as a catalyst for recovery

For some participants, motivation to mobilize was closely tied to their desire to regain independence and improve their physical function. Participants saw the BE-FIT app as a practical tool that supported their internal drive to recover by providing structure and direction. One participant stated, “*it’s motivating…we want to get back on our feet as soon as possible*” (ID 33). Another participant described how recovery itself became a reason to act: “*Just being in the hospital is motivation to get out of the hospital. We want to have freedom again*” (ID 46). For others, perceived benefit and routine reinforced motivation. One participant described this experience as “*a routine to follow…the routine was very helpful*” (ID 66). At the same time, another highlighted how even minimal effort mattered in recovery, “*any little thing that you can do helps…1% is 1%, grab it*” (ID 46). Together, these perspectives illustrate how motivation was grounded in recovery goals and the belief that small, consistent actions would lead to meaningful improvement.

#### Subtheme 1.2. Limited or fluctuating motivation

Although some participants showed strong engagement, others described motivation as inconsistent and dependent on physical or emotional state. Participants described fatigue, discomfort, and low energy as common barriers. Participants noted variability in adherence to BE-FIT, stating that there were “*days [I] didn’t want to do exercises*” (ID 22), and “*[I] didn’t do 3 times per day, sometimes [I was] too tired…[it] wasn’t regular*” (ID 98). This reflects how motivation fluctuated across the recovery trajectory.

Some participants described low motivation or limited engagement with the app, including a lack of interest, perceived low relevance, or minimal exploration of additional app features embedded within the app. One participant recognized adherence reflects intrinsic motivation: “*Only a few people will do the exercise. How motivated is that person to do the exercise?*” (ID 34). Another expressed low perceived relevance, stating, “*[I] don’t remember looking at the program*” (ID 69). Other participants also described minimal app interaction due to lack of understanding or need, such as, “*[I was] confused about the journaling feature…[I] did not use it*” (ID 31). These perspectives suggest that low motivation limited participants’ willingness to explore and sustain engagement with BE-FIT, particularly when they did not perceive a need for the program.

#### Subtheme 1.3. External factors facilitating patient motivation

Several external factors influenced participants’ motivation to mobilize, including the timing of the app’s introduction, encouragement from family and healthcare providers, and symptoms such as pain and fatigue. External encouragement from healthcare providers, research team members, or family members played a critical role in sustaining motivation. Participants with lower motivation often described needing reminders or reinforcement to continue engagement, stating, “*someone has to nudge you and motivate you, especially at the beginning*” (ID 30). A participant described how family was crucial to sustaining their motivation and added, “*it was a family thing…‘Have you moved?’, ‘Lift your legs.’ Encouragement from family helped a lot*” (ID 66). This participant also emphasized the influence of healthcare staff, noting, “*BE-FIT [was] recommended quite early even by a doctor*” (ID 66). Therefore, staff presence was impactful: “*[They] got on my case to use the app…[I am] grateful as it allowed me to recover better*” (ID 28). The absence of encouragement was linked to reduced engagement, with one participant mentioning, “*patients lack motivation in [the] hospital…nurses don’t mobilize patients enough*” (ID 90). These perspectives suggest that healthcare provider support is important for building motivation in patients with less intrinsic motivation. As one participant explained, “*connection helps motivation for demonstration and encouraging to try it*” (ID 46).

Participants also described increased engagement when BE-FIT was introduced at the time that aligned with their individual recovery needs. One participant described how introducing BE-FIT immediately after surgery encouraged movement, explaining, “*[I] was given [the] program before going home, and that helped motivate [me] to move [my] leg more…perfect timing; otherwise I wasn’t gonna move much*” (ID 46). However, some participants felt that the app should not be introduced until the first postoperative day, given patients’ potentially compromised condition immediately after surgery, including pain and medication-related side effects, despite BE-FIT’s purpose of facilitating early postoperative movement. Some felt that having access to the app before surgery would help them become familiar with the program and know what to expect during postoperative recovery. One participant emphasized the importance of timing when introducing BE-FIT, questioning whether the patients were ready to receive exercise information immediately after surgery: “*Think timing: Patient just got to [the] unit for recovery…not a criticism but in healthcare it’s about timing. Is the patient ready to receive this information? An hour after postop isn’t the best time to give the program*” (ID 90).

### Theme 2. Perceived benefits of BE-FIT program

Participants considered the BE-FIT app beneficial because of its simplicity, accessibility, and relevance to post-surgery needs. Rather than a single feature driving engagement, participants emphasized a combination of usable content, appropriate exercise design, visual guidance, and exercises for different recovery stages.

#### Subtheme 2.1. Exercises appropriate for the stage of recovery

Participants viewed the exercises as appropriate for the early stages of post-operative recovery as they found them simple, manageable, and aligned with their physical abilities immediately after surgery. Many participants also appreciated that the exercises encouraged gradual movement rather than strenuous activity, enabling them to achieve their mobility goals even when experiencing pain or limited mobility. One participant found the recommended five repetitions manageable and not overly demanding (ID 33). Similarly, another participant described the exercises as “*easy to do, [and I’m] not running a marathon here, just mobilizing*” (ID 90), which emphasizes that the program was realistic and achievable, especially during the early stages of recovery. One participant also appreciated that the exercises required no additional equipment and could easily be completed in the hospital setting (ID 25).

Participants particularly appreciated exercises performed in bed or from a chair. One participant shared that the “*bed-based exercises were good initially to recover right after surgery and slowly get out of bed with the chair-based exercises*” (ID 25). In contrast, another participant continued performing leg extensions each morning as it helped warm up their legs in the early stages of recovery (ID 46). Furthermore, participants described broader physical benefits, including improvements in mobility, strength, endurance, and respiratory function. As one participant stated, “*[the exercises] helped move [my] legs, neck, and body*” (ID 48), while another noted that “*breathing exercises helped clear mucus after surgery*” (ID 97). Collectively, participant responses suggest that exercises were practical and applicable to their stage of recovery.

#### Subtheme 2.2. Helpful variability

Participants appreciated that the BE-FIT program could accommodate individuals with varying mobility levels and changing rehabilitation needs as they recovered. The variety of exercises and gradual progression allowed participants to begin at an appropriate level and advance as their strength and confidence in mobilizing independently improved. One participant described being “*impressed by the variety of exercises,*” and appreciated “*the gradual increase in difficulty*” as recovery progressed (ID 25). Another participant explained, “*once [I] was comfortable, [I] moved on to other levels*” (ID 31). Participants valued the program because it could meet individuals wherever they were in recovery. At the same time, participants cautioned against making the program overly complex, explaining that introducing too many exercises may discourage participation as, “*people won’t do it*” (ID 71). Together, these findings highlight that participants valued the program’s flexibility, as it remained simple enough to encourage continued engagement while supporting gradual progression through recovery.

#### Subtheme 2.3. Clear instructions

Participants appreciated the exercise instructions in the BE-FIT app, particularly the combination of written information, diagrams, and instructional videos. One participant stated that “*the content delivery is really good*” (ID 26), while another appreciated that the videos and accompanying information were descriptive and easy to follow (ID 30). Participants noted the variability of different exercise demonstration formats: “*They showed the exercises in pictures and videos*” (ID 48). Participants found the videos helpful as they “*walked them through the exercises step by step*” (ID 29). In contrast, those less comfortable with technology found the diagrams in the handout helpful (ID 98). These findings suggest that presenting exercise instructions in multiple formats may have helped participants understand and perform the exercises independently.

### Theme 3. Recommendations

We specifically asked participants how we could improve the BE-FIT app and make it more user-friendly and accessible. Participants contributed ideas for individualizing the app, for ways it should complement, not replace, human support, for lowering barriers to access and use, and for enhancing the app’s ability to engage and retain interest and motivation.

#### Subtheme 3.1. Individualizing and enhancing BE-FIT

Participants most frequently expressed concern that the program should meet individual needs rather than follow a single standardized regimen for all. Standard exercises did not reflect differences in surgery type, ability, or stage of recovery, and participants requested modified and progressive options. One participant wanted a greater variety of exercises that could be adapted to their abilities and recovery progress, explaining that they wanted “*more adaptable exercises, not just 3 specific ones*” and eventually stopped performing the exercises when they were unable to progress (ID 82). Similarly, another observed that the app offered “*no modified exercise*” and suggested that such an option “*would be useful*” (ID 119). Additional recommendations included ankle, strength, resistance, and breathing exercises (ID 22, ID 28, ID 97).

Participants also emphasized the importance of boosting motivation through visible progress indicators and positive reinforcement. One participant said, “*healing isn’t just the body*” and suggested that positive feedback from the app could help “*promote the spirit*” (ID 46). Another participant suggested incorporating a perceived exertion rating as “*a nice way to track your effort*” and recognizing whether “*one day feels easier or harder*” (ID 26).

Participants suggested that BE-FIT could better support engagement by integrating with technologies and applications they already use, tailoring to individual preferences rather than operating in isolation. They suggested synchronizing activity data with their smartphone health application and smartwatches to allow “*having it all in [one] space*” (ID 52). Others envisioned integration with hospital services, including AI-powered navigation, appointment scheduling, and guidance (ID 46).

#### Subtheme 3.2. Complementing rather than replacing human support

A second common recommendation reflected that the app, although useful, could not replace human support. Participants highlighted the importance of rehabilitation professionals providing mobility guidance and education alongside the app, particularly when exercises were physically demanding (ID 71). As one participant explained, “*I need more help than just your app. I need someone to watch me and teach me to do the exercises*” (ID 92). Participants further emphasized the importance of human interaction, stating that “*people sometimes can’t be replaced [by technology]*” (ID 90). As such, they recommended incorporating opportunities for social connection through group-based exercise classes, hospital activities, and other social activities within the app (ID 46, ID 90).

#### Subtheme 3.3. Lowering barriers to access and use

A third recommendation focused on simplifying app access and navigation, particularly for older adults and those with less technological experience. Some participants felt that the app needed a more engaging introduction with a stronger initial “*hook*” (ID 34), along with clearer guidance on where to begin when first opening the app. As such, participants suggested simplifying the sign-up process and reducing the number of steps required to access the content. Early assistance such as “*hand-holding initially to encourage people to use it*” (ID 25), was highlighted as important for maintaining motivation and adherence. One participant explained that although enlarging the font disrupted the interface, it remained important because “*large font helps the elderly see*” (ID 34).

## Discussion

Our qualitative findings indicate that participants viewed the Bedside Exercises for hospital FITness (BE-FIT) Hospital Recovery App as an accessible, practical tool that provided simple, achievable exercises, clear visual instructions, and structured activity during the initial stages of recovery. Participants also appreciated that the exercises matched their limited postoperative mobility and that varied formats, such as videos and diagrams, helped them perform exercises independently. Participants’ appreciation of visual aids embedded in the BE-FIT app aligns with previous findings that patients repeatedly accessed short instructional videos, particularly those demonstrating physiotherapy exercises [30]. These findings highlight the value of concise visual content in providing accessible postoperative information to promote exercise and recovery.

Motivation emerged as a central determinant of engagement with BE-FIT. Participants who perceived mobilization as an important step toward recovery and regaining independence were more likely to incorporate the program into their daily routines without external prompting. In contrast, those experiencing postoperative side effects often delayed or avoided exercises despite understanding their benefits. Although digital health applications can support patient education [30], and promote motivation and engagement throughout recovery [31, 32], technological confidence also influenced participants’ willingness to engage with BE-FIT, especially during initial use. Aligned with this, previous research states the importance of assessing patients’ digital health literacy and providing technological support as needed to ensure engagement with digital interventions [30, 32]. Supporting participants’ technological abilities may help sustain motivation with digital health interventions, potentially encouraging self-directed learning needed to engage in BE-FIT exercises during a critical recovery period.

Our findings also suggest that BE-FIT functions best when healthcare providers reinforce the importance of early mobilization and encourage participation. From a provider perspective, clinicians have been found to support postoperative digital rehabilitation applications, as they can reassure patients about accessible recovery information through the app [33] rather than direct patient-provider services, thereby reducing the healthcare system burden. Using the digital application can also increase autonomy [34], as patients can access exercises and appropriate health resources without waiting on intervention from a healthcare professional. Some participants preferred individualized, in-person support from clinicians during mobilization, consistent with findings that patients valued encouragement, assistance, and support from healthcare professionals when mobilizing [35].

A notable finding was the misalignment between BE-FIT’s intended purpose and participants’ expectations. BE-FIT was designed as a short-term postoperative inpatient intervention to facilitate safe mobility until patients reach long-term rehabilitation options. However, some participants expected the program to provide a more comprehensive rehabilitation plan and assist them with long-term recovery after hospital discharge, particularly if they did not have access to community physiotherapy services. Similar findings suggest that although digital apps can provide appropriate patient education, they cannot replace clinical assessments and treatments provided by physical rehabilitation [36]. This distinction becomes important given persistent barriers to accessing outpatient rehabilitation, which may indirectly encourage patients to rely on digital resources instead of the formal rehabilitation services which are more clinically appropriate.

Interestingly, without further prompting, some participants sought formal rehabilitation with physiotherapy after discharge to adapt the exercises to meet their changing needs with increased mobility post-surgery. This observation suggests that the program’s greatest contribution may not be the exercises themselves but its ability to motivate participants to pursue further rehabilitation and self-management, especially when many patients may be hesitant to move. For some, rather than encouraging long-term dependence on an introductory digital application, BE-FIT appeared to increase patients’ confidence not only in the initial stages of postoperative mobility but also in transitioning to broader rehabilitation programs. This interpretation is consistent with evidence suggesting that digital rehabilitation interventions may be most beneficial when they empower patients to actively participate in their recovery [32] while complementing, rather than replacing, professional rehabilitation services [36].

### Strengths & Limitations

Some participants expressed a neutral stance or showed limited engagement, resulting in less detailed responses and reducing the depth of certain findings. Social-desirability bias may have influenced participants’ responses, as they may have been more inclined to provide favourable feedback about BE-FIT or responses they perceived as aligning with the interviewer’s expectations.

### Implications

The findings have several implications for future clinical practice. First, BE-FIT should complement, not replace, rehabilitation services. Although participants valued the program’s support for early mobilization, some still required additional encouragement and individualized guidance tailored to their specific mobility needs. This highlights the importance of rehabilitation services beyond the digital BE-FIT program, as physiotherapists can assess patients’ mobility in person and intervene appropriately. Second, introducing BE-FIT before surgery may help participants understand its role and become familiar with the program, as pain, fatigue, and postoperative medications may limit engagement and understanding immediately after surgery.

Finally, BE-FIT should serve as a bridge to ongoing rehabilitation rather than as an endpoint. Clearer communication from clinicians about immediate postoperative versus ongoing rehabilitation may help prevent the app from being viewed as a standalone intervention and, instead, as an aid that helps the individual mobilize safely enough to progress to more challenging exercises supervised by physical therapy.

## Conclusion

The BE-FIT – Hospital Recovery App is a valuable, relatively low-cost tool that complements clinical care by supporting patient education and early postoperative mobilization. It provides patients with accessible exercise guidance to initiate mobilization and sustain participation in recovery as they transition to further rehabilitation services, helping address gaps in support when healthcare resources are limited. Participants described how the exercises helped reduce stiffness, supported physical recovery, and helped establish a routine, which they perceived as contributing to greater knowledge, confidence, motivation, and overall well-being. These experiences highlight the potential of BE-FIT to empower patients with the knowledge and confidence to take an active role in their postoperative recovery. Participants also identified opportunities to further personalize the program to meet individual needs, including additional exercise options and integration with other health applications and technologies. Introducing BE-FIT preoperatively may further support patient education and preparation, allowing patients to become familiar with the program before surgery. Further research should explore the value of preoperative introduction and its potential to enhance patient knowledge, confidence, and participation in early postoperative mobilization.

## Data Availability

To maintain participant confidentiality and protect potentially identifiable information, the qualitative interview data collected for this study are not publicly available. All relevant data are within the manuscript and its Supporting Information files.

## Acknowledgements

We thank the clinical staff and healthcare professionals on the surgical units at the implementation hospital for their ongoing support of BE-FIT and assistance with participant recruitment.

## Supporting information

**S1 File. BE-FIT program handouts.**

**S2 File. COLLECT semi-structured interview consent and guide.**

**S3 File. COREQ checklist.**

## References

1. Tazreean R, Nelson G, Twomey R. Early mobilization in enhanced recovery after surgery pathways: current evidence and recent advancements. J Comp Eff Res. 2021 Nov;11(2):121–9. doi:10.2217/cer-2021-0258

2. Ljungqvist O, Scott M, Fearon KC. Enhanced Recovery After Surgery: a review. JAMA Surg. 2017 Mar 1;152(3):292–8. doi:10.1001/jamasurg.2016.4952

3. de Almeida EPM, de Almeida JP, Landoni G, Galas FRBG, Fukushima JT, Fominskiy E, et al. Early mobilization programme improves functional capacity after major abdominal cancer surgery: a randomized controlled trial. Br J Anaesth. 2017 Nov 1;119(5):900–7. doi:10.1093/bja/aex250

4. Ni YX, Li Z, Zhou LL, Gong S. Factors influencing early mobilisation for patients undergoing pancreatic surgery from multiple perspectives: a qualitative descriptive study. BMJ Open. 2023 Dec 1;13(12). doi:10.1136/bmjopen-2023-077419

5. Twomey R, Matthews TW, Nakoneshny S, Schrag C, Chandarana SP, Matthews J, et al. Impact of early mobilization on recovery after major head and neck surgery with free flap reconstruction. Cancers. 2021 Jun;13(12):2852. doi:10.3390/cancers13122852

6. Ripolls-Melchor J, Aldecoa C, Ferníndez-Garc¡a R, Varela-Durín M, Aracil-Escoda N, Garc¡a-Rodr¡guez D, et al. Early mobilization after total hip or knee arthroplasty: a substudy of the POWER.2 study. Braz J Anesthesiol. 2021 Jun 10;73(1):54–71. doi:10.1016/j.bjane.2021.05.008

7. Dort JC, Farwell DG, Findlay M, Huber GF, Kerr P, Shea-Budgell MA, et al. Optimal perioperative care in major head and neck cancer surgery with free flap reconstruction: A consensus review and recommendations from the enhanced recovery after surgery society. JAMA Otolaryngol Head Neck Surg. 2017 Mar 1;143(3):292–303. doi:10.1001/jamaoto.2016.2981

8. Gustafsson UO, Scott MJ, Hubner M, Nygren J, Demartines N, Francis N, et al. Guidelines for perioperative care in elective colorectal surgery: Enhanced Recovery After Surgery (ERAS®) Society recommendations: 2018. World J Surg. 2019;43(3):659–695. doi:10.1007/s00268-018-4844-y

9. Huang J, Shi Z, Duan FF, Fan MX, Yan S, Wei Y, et al. Benefits of early ambulation in elderly patients undergoing lumbar decompression and fusion surgery: a prospective cohort study. Orthop Surg. 2021 Jun;13(4):1319–26. doi:10.1111/os.12953

10. Elia C, Schoenfeld C, Bayer O, Ewald C, Reinhart K, Sakr Y. The impact of age on outcome after major surgical procedures. J Crit Care. 2013 Aug;28(4):413–20. doi:10.1016/j.jcrc.2012.12.010

11. Jahan AM. Insight into functional decline assessment in older adults: a physiotherapist’s perspective. Arch Gerontol Geriatr Plus. 2024 Dec;1(4):100048. doi:10.1016/j.aggp.2024.100048

12. Li Y, Pederson JL, Churchill TA, Wagg AS, Holroyd-Leduc JM, Alagiakrishnan K, et al. Impact of frailty on outcomes after discharge in older surgical patients: a prospective cohort study. CMAJ. 2018 Feb 20;190(7):E184–90. doi:10.1503/cmaj.161403

13. Schwab L, De Baets S, De Keyser E, Moreels T, Tambeur J, De Vriendt P. Functional Capacity and Functional Ability in an Aging Population: A Scoping Review. Gerontologist. 2025 Jun 12;65(7):gnaf141. doi:10.1093/geront/gnaf141. PMID: 40411476.

14. World Health Organization. Ageing and health [Internet]. Geneva: WHO; 2025 Oct 1 [cited 2026 May 2]. Available from: https://www.who.int/news-room/fact-sheets/detail/ageing-and-health

15. Becher RD, Vander Wyk B, Leo-Summers L, Desai MM, Gill TM. The incidence and cumulative risk of major surgery in older persons in the United States. Ann Surg. 2023 Jan;277(1):87–92. doi:10.1097/SLA.0000000000005077

16. Khadaroo RG, Warkentin LM, Wagg AS, Padwal RS, Clement F, Wang X, et al. Clinical effectiveness of the Elder-Friendly Approaches to the Surgical Environment initiative in emergency general surgery. JAMA Surg. 2020 Apr 15;155(4):e196021. doi:10.1001/jamasurg.2019.6021

17. Goodarzi F, Khoshravesh S, Ayubi E, Bashirian S, Barati M. Psychosocial determinants of functional independence among older adults: a systematic review and meta-analysis. Health Promot Perspect. 2024 Mar 14;14(1):32–43. doi:10.34172/hpp.42354

18. Lee SK, Rowe BH, Mahl SK. Increased private healthcare for canada: is that the right solution? Healthc Policy. 2021 Feb;16(3):30–42. doi:10.12927/hcpol.2021.26435

19. Clement F, Sutherland JM. Spending on healthcare: what is the right number? Healthc Policy. 2024 Aug;19(4):6–18. doi:10.12927/hcpol.2024.27379

20. Geelen SJG, van Dijk-Huisman HC, de Bie RA, Veenhof C, Engelbert R, van der Schaaf M, et al. Barriers and enablers to physical activity in patients during hospital stay: a scoping review. Syst Rev. 2021 Nov 4;10(1):293. doi:10.1186/s13643-021-01843-x

21. McComb A, Warkentin LM, McNeely ML, Khadaroo RG. Development of a reconditioning program for elderly abdominal surgery patients: the Elder-friendly Approaches to the Surgical Environment–BEdside reconditioning for Functional ImprovemenTs (EASE-BE FIT) pilot study. World J Emerg Surg. 2018 Dec;13(1):21. doi:10.1186/s13017-018-0180-7

22. Inayat S, Younas A. Choosing an analytical approach in qualitative descriptive studies. Creat Nurs. 2025 Nov;31(4):438–439. doi: 10.1177/10784535251390542

23. Bradshaw C, Atkinson S, Doody O. Employing a qualitative description approach in health care research. Glob Qual Nurs Res. 2017 Jan 1;4:2333393617742282. doi:10.1177/2333393617742282

24. Michie S, van Stralen MM, West R. The behaviour change wheel: a new method for characterising and designing behaviour change interventions. Implement Sci. 2011 Apr 23;6:42. doi: 10.1186/1748-5908-6-42

25. Tombs M, Strange H. Using qualitative questionnaires in medical education research. Perspect Med Educ. 2024 May 6;13(1):280–7. doi:10.5334/pme.1102

26. Elo S, Kyngäs H. The qualitative content analysis process. J Adv Nurs. 2008;62(1):107–15. doi:10.1111/j.1365-2648.2007.04569.x

27. Graneheim UH, Lindgren BM, Lundman B. Methodological challenges in qualitative content analysis: a discussion paper. Nurse Educ Today. 2017 Sep;56:29–34. doi:10.1016/j.nedt.2017.06.002

28. Gunbayi I. Rigor in qualitative research. Journal of Action Qualitative & Mixed Methods Research. 2024;3(2):1–7. doi:10.5281/zenodo.13256320

29. Tong A, Sainsbury P, Craig J. Consolidated criteria for reporting qualitative research (COREQ): a 32-item checklist for interviews and focus groups. Int J Qual Health Care. 2007 Dec;19(6):349–57. doi:10.1093/intqhc/mzm042

30. Timmers T, Janssen L, van der Weegen W, Das D, Marijnissen WJ, Hannink G, et al. The effect of an app for day-to-day postoperative care education on patients with total knee replacement: randomized controlled trial. JMIR Mhealth Uhealth. 2019 Oct 21;7(10):e15323. doi:10.2196/15323

31. Pecorelli N, Fiore JF, Kaneva P, Somasundram A, Charlebois P, Liberman AS, et al. An app for patient education and self-audit within an enhanced recovery program for bowel surgery: a pilot study assessing validity and usability. Surg Endosc. 2018 May;32(5):2263–73. doi:10.1007/s00464-017-5920-3

32. Robinson A, Oksuz U, Slight R, Slight S, Husband A. Digital and mobile technologies to promote physical health behavior change and provide psychological support for patients undergoing elective surgery: meta-ethnography and systematic review. JMIR Mhealth Uhealth. 2020;8(12):e19237. doi:10.2196/19237

33. Beesoon S, Drobot A, Smokeyday M, Ali AB, Collins Z, Reynolds C, et al. Patient and provider experiences with a digital app to improve compliance with Enhanced Recovery After Surgery (ERAS) protocols: mixed methods evaluation of a Canadian experience. JMIR Form Res. 2023;7:e49277. doi:10.2196/49277

34. Davergne T, Meidinger P, Dechartres A, Gossec L. The effectiveness of digital apps providing personalized exercise videos: systematic review with meta-analysis. J Med Internet Res. 2023;25:e45207. doi:10.2196/45207.

35. Thörn RW, Forsberg A, Ahlstrand R, Anderzén-Carlsson A. Immediate mobilisation after elective colorectal surgery—patients’ and healthcare professionals’ experiences: a qualitative study. Scand J Caring Sci. 2025;39(3):e70072. doi:10.1111/scs.70072

36. D’Ambrosio PD, Passos FS, da Nobrega Oliveira RE, Alvarenga-Bezerra V, Hirayama P, Kawano AH, et al. Mobile applications in enhanced recovery after surgery: a systematic review of protocol adherence and outcomes. Mhealth. 2026 Jan 27;12:9. doi:10.21037/mhealth-25-37

